# Inequities in health service and screening uptake among UK healthcare workers: a cross-sectional analysis

**DOI:** 10.64898/2026.11.30.26369261

**Authors:** Christopher A. Martin, Joel Owen, Anna Guyatt, Asta Medisauskaite, Asad Masood, Katherine Woolf, Aletta E. Schutte, Cathie Sudlow, Kamlesh Khunti, Manish Pareek

## Abstract

**Background:** Occupational and preventative health services can support workforce wellbeing, but there is limited information on whether healthcare workers (HCWs) use these services. We examined whether use of occupational and preventative health services varied by occupation, ethnicity and migration status among UK HCWs.

**Methods:** Cross-sectional analysis of data from the sixth wave of The United Kingdom Research study into Ethnicity and COVID-19 outcomes in Healthcare workers (UK-REACH) (November 2024 - April 2025).

**Findings:** Our sample of 9,118 HCWs was predominantly female (73.6%), with a median age of 39 years (IQR: 30-52). Approximately one-third (35.8%) were from an ethnic minority background. White, Asian, and Black overseas-born staff had lower odds than White UK-born staff of reporting having accessed any healthcare services (e.g. Asian overseas-born: aOR 0.54, 95%CI 0.47 – 0.63). In UK-born groups, Asian staff were less likely to report health service utilisation than White staff (aOR 0.72, 95%CI 0.58 – 0.90). Odds for reporting having accessed cervical or bowel cancer screening were significantly lower in Asian overseas-born staff than White UK-born staff (Cervical: aOR 0.62, 95%CI 0.50 – 0.76; Bowel: aOR 0.68, 95%CI 0.48 - 0.95).

**Interpretation:** Ethnic and occupational inequalities in HCW service access warrant investigation to determine whether they reflect differences in need, eligibility, awareness or structural barriers to service use. Whilst findings suggest that some patterns of access to healthcare services may be similar in HCWs to the general population, access may potentially be lower for some services in the HCW group.

**Funding:** UK-REACH was funded by MRC & NIHR: MR/V027549/1 and by NIHR under the I-CARE study: NIHR157268.

**Research in context:** *Evidence before this study:* In order to identify existing literature on occupational and preventative health service use amongst healthcare workers, we searched Medline and PubMed on 10/08/2026 using the following keywords: (“healthcare staff” OR “healthcare workers” OR “health personnel” OR “health professional”) AND (“screening uptake” OR “health service use” OR “occupational health”). Search words were restricted to titles. No restrictions on dates or language were used in the search. The search yielded 52 studies. Screening revealed only a small number of papers reporting findings on the use or uptake of preventative health, screening or occupational health services amongst healthcare staff. These studies reported on either access to occupational health services (n=2) or uptake of screening for COVID-19 (n=2). We identified no papers reporting on uptake of wider health services or screening, and none that explored how uptake of health services varied by ethnicity or migration status.

*Added value of this study:* This cross-sectional analysis of 9,118 UK healthcare workers is the first to explore ethnic, migration-related and occupational variation in uptake of a wide range of health services (e.g. occupational health, cancer screening) amongst healthcare workers. This is important given the wide range of professional roles and the substantial and increasing ethnic diversity of the healthcare workforce in the UK. Further, given the importance of HCW health for the effective delivery of healthcare services, understanding whether and how patterns of service uptake in HCWs differ from those seen in the general population may be important. Our findings highlight significant ethnic, migratory, and occupational differences in uptake of a range of health services among UK healthcare workers. Our study aligns closely with key policy aims of the UK government described in *Fit for the Future: 10 Year Health Plan for England*, such as improving workforce wellbeing and reducing health inequalities.

*Implications of all the available evidence:* Our findings have important implications for policy and practice; identifying workforce groups potentially at risk of unmet preventative health needs. Lower odds of accessing any preventative or occupational health service were identified in Medical staff when compared to other occupational groups. Staff from Asian and Black ethnic groups (especially those born overseas) also had lower odds of accessing any preventative or occupational health service. When considered alongside the wider literature regarding the health and wellbeing of the healthcare workforce, our findings indicate that interventions to increase uptake of preventative and occupational health services among healthcare worker groups with lower engagement are warranted. Targeted efforts to address inequalities in specific preventative health areas (e.g. the lower odds of accessing cervical or bowel cancer screening identified in Asian overseas-born staff) may also be required.

## Background

The UK National Health Service (NHS) is one of the world’s largest employers [1]. It has a highly diverse workforce both in terms of occupational roles and ethnicity, and employs a large number of workers born overseas [2]. Sickness absence rates in the NHS are approximately double those of other UK public sector and private sector employers [3]. The reasons for this are incompletely understood, but likely relate to the unique occupational challenges faced by healthcare workers (HCWs), including high stress working environments, long hours, shift work, emotional fatigue, exposure to infectious pathogens, and the physical demands of certain healthcare professions [4]. HCW health is critical, not only for the individual, but also for the population at-large as ill-health in HCWs directly impacts patient care [3, 5, 6] and is associated with intention to leave an already overstretched NHS workforce [7, 8]. For these reasons, reducing NHS sickness absence rates is a priority of the UK Government [9].

In the general population, appropriate use of healthcare and preventative health services appears to be associated with improved health outcomes in several domains [10–12]. In the UK for example, recipients of NHS Health Checks had lower subsequent multi-organ disease or mortality outcomes than matched counterparts [13], regular engagement with routine diabetes care was associated with lower mortality in diabetes patients [14], and attending cervical cancer screening was found to be associated with significantly reduced mortality relative to non-attenders [15]. In the field of occupational health too, contemporary evidence suggests a potentially important role for occupational health services in supporting worker health and work outcomes [16, 17].

Despite the importance of HCW health, little is known about how HCWs engage with occupational health services, how they use health services more broadly, or how they access preventative health and screening services. This may be important, since the demands of long shifts and unpredictable working patterns common to many healthcare professions may render engaging with health services challenging, and variation in such matters across professions may mean that barriers to engagement vary across the workforce [4]. Further, whilst existing literature identifies inconsistencies regarding how health and lifestyle behaviours in healthcare workers compare to those of the wider population [18, 19], the professional knowledge and status of this population mean that health behaviours and attitudes may be expected to differ from the wider population.

Emerging evidence indicates that the prevalence and patterning of long-term and multiple long-term conditions amongst HCWs varies by occupational and demographic characteristics [20], but it is unclear whether service use varies across the same groups. We therefore examined whether self-reported use of any health service, or occupational, preventative health, and screening services in particular, varied by occupation, ethnicity and migration status among UK healthcare workers.

## Methods

### Ethics

Ethical approval was obtained for this study via the Health Research Authority (Brighton and Sussex Research Ethics Committee; ethics reference: 20/HRA/4718) and registered with ISRCTN (Reference ISRCTN 11811602). All participants gave written informed consent to participate.

### Study Design

We conducted a cross-sectional analysis of data from the sixth wave of The United Kingdom Research study into Ethnicity and COVID-19 outcomes in Healthcare workers (UK-REACH). Wave 6 of UK-REACH was administered between November 2024 and April 2025. The study protocol, inclusion criteria, aims and objectives for UK-REACH have been extensively described elsewhere [21]. However, in brief, UK-REACH is a large, longitudinal cohort study which was established to explore the relationship between ethnicity and the mental and physical health effects of COVID-19 on HCWs. UK-REACH was established in 2020, with data collection for Wave 1 launched in December of that year.

### Participants

Participants for the present study were drawn from the sixth wave of the UK-REACH study. Wave 6 included participants who had been recruited at Wave 1 and formed part of the cohort since then, as well as an additional cohort of staff who had joined healthcare since 2021. Eligibility criteria were: HCWs (including clinical and non-clinical or ancillary staff) aged 16 years or over, working in health and social care in the UK, or registered with one of the UK health regulators [21–23].

### Outcomes

Our outcomes were derived from the questionnaire items described below in Table 1.

**Table 1.** Questionnaire items.

| 1. *“In the last 12 months, have you used any of the following healthcare services or support?”* |  |  |  |  |  |  |  |  |
|---|---|---|---|---|---|---|---|---|
| *None* | *Emergency Department* | *Walk-in centre / urgent care centre* | *NHS GP* | *Private healthcare* | *Occupational health at your workplace* | *Colleagues/family/friends who are healthcare providers* |  |  |
| 2. *“In the last 12 months, which of the following health checks or screens have you had? Please select all that apply. We appreciate some options may not be applicable to you”* |  |  |  |  |  |  |  |  |
| *None* | *An NHS Health Check* | *My blood sugar checked (or checked it myself)* | *My blood pressure checked (or checked it myself)* | *Stop smoking services* | *Breast screening* | *Cervical screening* | *Bowel cancer screening* | *Abdominal aortic aneurysm screening* |

We generated a binary outcome for reported use of each service in the previous 12 months, and a composite binary outcome indicating use of any listed healthcare or occupational health service in the previous 12 months. We also generated a separate binary outcome for each reported health check or screening programme. Although NHS Health Checks typically include both blood glucose and blood pressure checks, we created distinct variables for each these tests, to reflect the fact that these can be offered as stand-alone tests, and usage may therefore be distinct. Our aim was to examine variation by demographic and occupational characteristics that may be routinely available to employers or occupational health services. We therefore present results by age, sex, occupational group and a ten-level variable combining the five broad Office for National Statistics ethnic groups with migration status (UK-born or overseas-born). We constructed this 10-level ethnicity-migration variable as earlier work from the cohort has demonstrated important differences in health and other outcomes based on migration status, within broad ethnic groups [20, 24]. We excluded participants who did not answer either of the two questionnaire items.

### Statistical analyses

We first describe the cohort in terms of frequency and percentage of HCWs who had utilised a health service stratified by age, sex, ethnicity, migration status and occupation. We then used multivariable logistic regression adjusted for these same sociodemographic and occupational features (age, sex, ethnicity, migration status and occupation) to test associations with the outcomes and present results as adjusted odds ratios (aORs) and 95% confidence intervals (95% CIs). A complete-case analysis approach was used. In the analysis of screening interventions, we excluded people who would be ineligible for the particular screening test of interest from that analysis (for details see supplementary information) and for blood glucose and blood pressure checks we excluded those who reported a diagnosis of diabetes or hypertension respectively. It is important to note that many of the screening tests are not intended to be conducted annually and therefore we would expect a large proportion of the cohort not to have participated in these screening programmes in the last 12 months. However, if access to and engagement with screening services did not differ by ethnicity or occupation, we would not expect to see variation in reported uptake once other relevant sociodemographic factors (e.g. age, sex) had been accounted for.

Where exclusions resulted in low numbers of participants in the analysis, we used less granular categories of occupation and/or adjusted for ethnicity and migration status separately. For some screening measures (abdominal aortic aneurysm screening and stop smoking services) exclusions meant numbers in the analysis were too small to be informative. We focus on screening uptake and use of any health service or use of Occupational Health in our main analysis, but present results of using other health services (GP, private healthcare care, care via colleagues, family or friends who are healthcare providers) in the supplementary information. We conducted a sensitivity analysis of health service use excluding those who reported any long-term conditions (see supplementary information for a list) to reduce the likelihood that included HCWs were accessing services as part of routine follow up for previously diagnosed chronic conditions.

## Results

Formation of the analysed sample is shown in Figure 1 and a description of this sample is provided in Table 1. After exclusions, 9,118 HCWs (from a total of 10,543 who answered the questionnaire) were included in the analysis of health service utilisation. The sample was approximately three-quarters female (73.6%), with a mean age of 41 years, and a median of 39 years (IQR:30-52). Just over a third of the sample were from ethnic minority backgrounds (35.8%) and just over one-third were born overseas (35.2%). Allied Health Professionals (27.4%), Nursing and Midwifery staff (26.3%), and Medical staff (16.8%) were the largest professional groupings.

**Figure 1.**
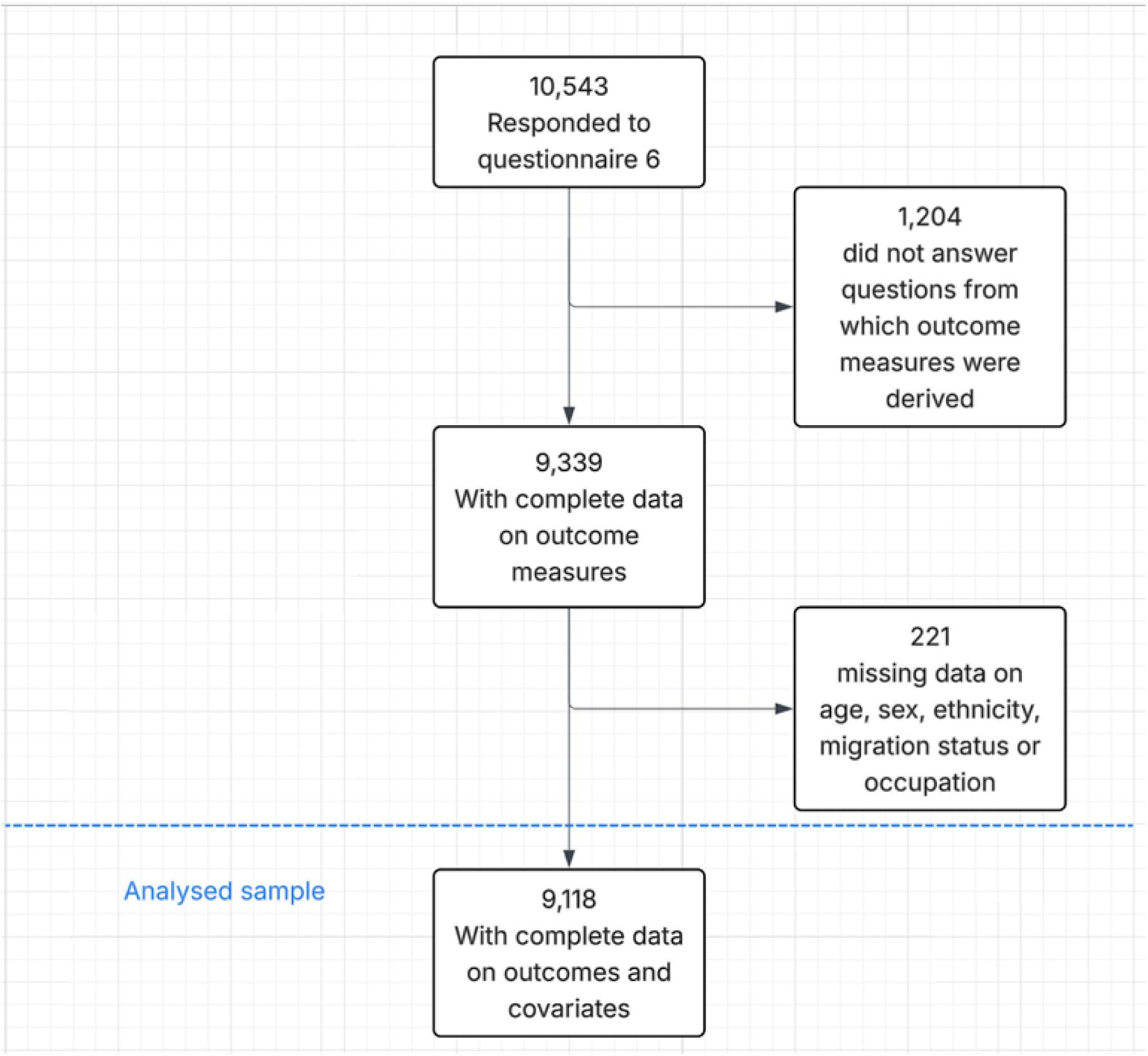
Formation of the analysed sample

Approximately three-quarters (78.6%) of the sample reported having used a healthcare service (including Occupational Health) in the last year. A much smaller proportion (14.9%) reported having accessed Occupational Health services specifically in the last year. The number of HCWs included in analysis of screening uptake was dependent on the screening measure in question and is given in the relevant Table. Results for logistic regression analyses of access to other health services (e.g. Emergency Department, GP, etc.) are presented in Supplementary Tables 1 and 2.

**Table 1:** Description of the cohort stratified by covariates and access to any health services or occupational health.

| **Variable** | **Did not access any service<br>1,949 (21.4%)** | **Accessed any service<br>7,169 (78.6%)** | **Did not access occupational health<br>7,762 (85.1%)** | **Accessed occupational health<br>1,356 (14.9%)** |
|---|---|---|---|---|
| **Age in years** |  |  |  |  |
| 20 to <30 | 499 (25.6) | 1,692 (23.6) | 1,810 (23.3) | 381 (28.1) |
| 30 to <40 | 546 (28.0) | 2,009 (28.0) | 2,158 (27.8) | 397 (29.3) |
| 40 to <50 | 363 (18.6) | 1,309 (18.3) | 1,411 (18.2) | 261 (19.3) |
| 50 to <60 | 303 (15.6) | 1,306 (18.2) | 1,363 (17.6) | 246 (18.1) |
| ≥60 | 238 (12.2) | 853 (11.9) | 1,020 (13.1) | 71 (5.2) |
| **Sex** |  |  |  |  |
| Male | 792 (40.6) | 1,612 (22.5) | 2,111 (27.2) | 293 (21.6) |
| Female | 1,157 (59.4) | 5,557 (77.5) | 5,651 (72.8) | 1,063 (78.4) |
| **Occupational group** |  |  |  |  |
| Doctors and medical support | 518 (26.6) | 1,010 (14.1) | 1,385 (17.8) | 143 (10.6) |
| Nursing, NAs, midwives | 398 (20.4) | 1,998 (27.9) | 1,964 (25.3) | 432 (31.9) |
| AHPs | 467 (24.0) | 2,030 (28.3) | 2,099 (27.0) | 398 (29.4) |
| Pharmacy | 85 (4.4) | 267 (3.7) | 317 (4.1) | 35 (2.6) |
| Healthcare scientist | 77 (4.0) | 310 (4.3) | 328 (4.2) | 59 (4.4) |
| Ambulance | 80 (4.1) | 270 (3.8) | 250 (3.2) | 100 (7.4) |
| Dental | 149 (7.6) | 453 (6.3) | 554 (7.1) | 48 (3.5) |
| Optical | 24 (1.2) | 113 (1.6) | 133 (1.7) | 4 (0.3) |
| Administrative | 48 (2.5) | 289 (4.0) | 290 (3.7) | 47 (3.5) |
| Other | 103 (5.3) | 429 (6.0) | 442 (5.7) | 90 (6.6) |
| **Ethnicity and migration status** |  |  |  |  |
| White UK | 850 (43.6) | 4,077 (56.9) | 4,072 (52.5) | 855 (63.1) |
| White overseas | 188 (9.7) | 742 (10.4) | 813 (10.5) | 117 (8.6) |
| Asian UK | 138 (7.1) | 390 (5.4) | 465 (6.0) | 63 (4.7) |
| Asian overseas | 433 (22.2) | 884 (12.3) | 1,183 (15.2) | 134 (9.9) |
| Black UK | 33 (1.7) | 120 (1.7) | 135 (1.7) | 18 (1.3) |
| Black overseas | 168 (8.6) | 505 (7.0) | 594 (7.7) | 79 (5.8) |
| Mixed UK | 50 (2.6) | 198 (2.8) | 204 (2.6) | 44 (3.2) |
| Mixed overseas | 27 (1.4) | 95 (1.3) | 101 (1.3) | 21 (1.6) |
| Other UK | 11 (0.6) | 37 (0.5) | 41 (0.5) | 7 (0.5) |
| Other overseas | 51 (2.6) | 121 (1.7) | 154 (2.0) | 18 (1.3) |

Figure 1A shows the associations of demographic and occupational covariates with accessing any health service. Female HCWs had twice the odds of reporting having accessed a health service in the past 12 months compared to male HCWs (aOR 2.00, 95%CI 1.79 – 2.24, p<0.001). All occupational groups apart from dentists were significantly more likely to report having accessed a healthcare service than doctors; for example administrative staff had over twice the odds (aOR 2.27, 95% CI 1.63 – 3.15, p<0.001), and nursing staff and associated roles had just under twice the odds (aOR 1.90, 95% CI 1.62 – 2.23 <0.001). Overseas-born HCWs (other than those of Mixed or White ethnicity) had lower odds than White UK-born individuals of accessing health services (e.g. Asian overseas: aOR 0.54, 95%CI 0.47 – 0.63, p<0.001; Black overseas: 0.70, 95%CI 0.57 – 0.86, p<0.001). In UK-born groups, only Asian HCWs were less likely to report health service utilisation than White UK-born HCWs (aOR 0.72, 95%CI 0.58 – 0.90, p=0.004). Sensitivity analyses excluding participants with long-term conditions produced similar findings (Supplementary Figure 1).

**Figure 1A.**
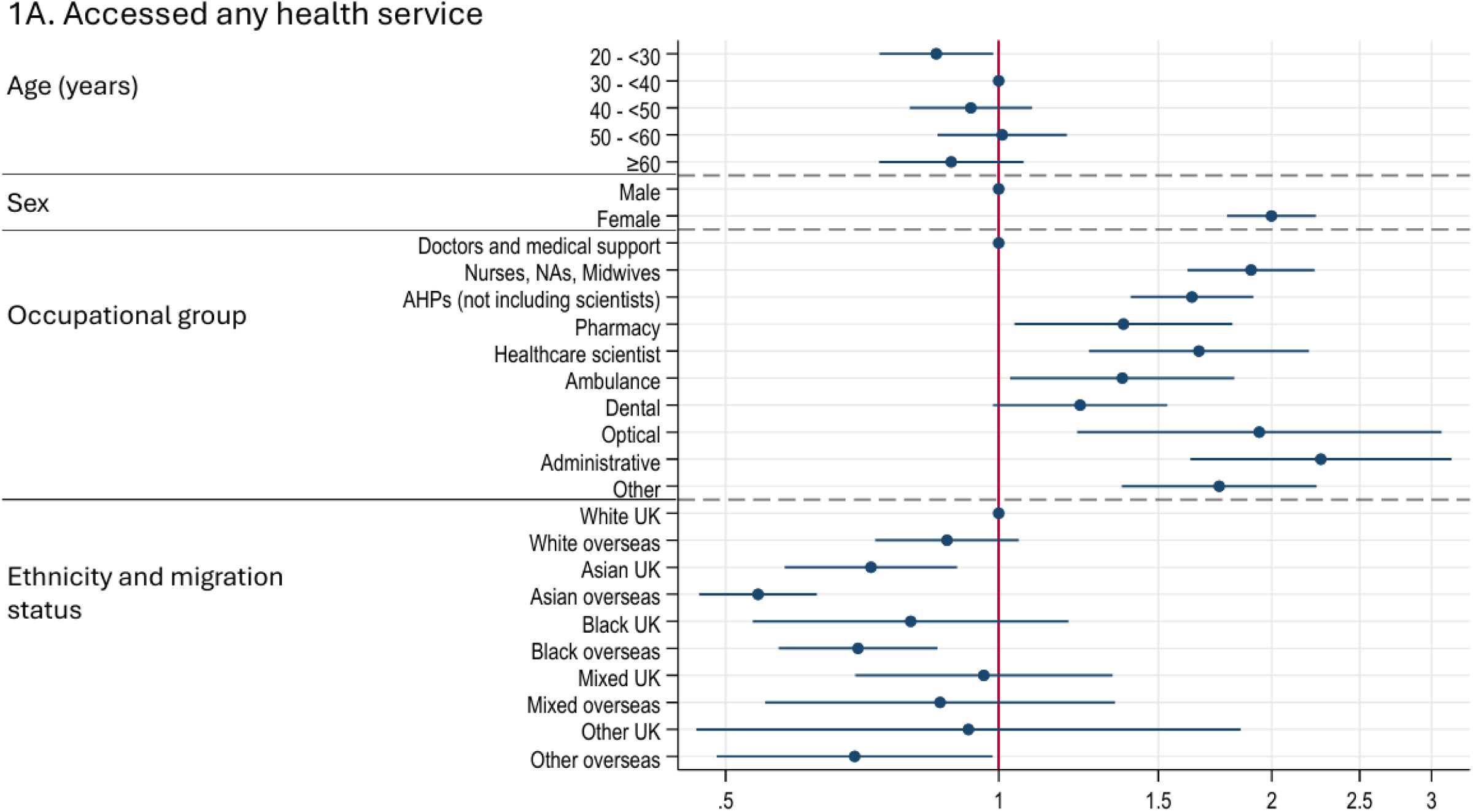
Forest Plots of adjusted Odds Ratios (aORs) and 95%CIs for access to any health service. Models adjusted for age, sex, ethnicity, migration status, and occupation.

Patterns of reporting accessing Occupational Health services are shown in Figure 1B. Those aged 60 years or older had lower odds of reporting having accessed Occupational Health services than those aged between 30 and <40 years (aOR 0.33, 95%CI 0.25 – 0.43, p<0.001). Females had slightly higher odds of accessing Occupational Health than males (aOR 1.18, 95%CI 1.02 – 1.37, p=0.02). Occupational patterns of Occupational Health use were similar to health service use overall apart from for staff in pharmacy, dental and optical groups. Staff in these groups had reduced odds of Occupational Health access compared to medical staff – although this was significant for dental and optical staff only. Ambulance staff had almost three times the odds of reporting accessing Occupational Health as medical staff (aOR 2.86, 95%CI 2.12 – 3.87). Compared to White UK-born HCWs, overseas-born staff from White (aOR 0.68, 95%CI 0.56 – 0.85, p<0.001), Asian (aOR 0.57, 95%CI 0.47 – 0.70, <0.001) and Black (aOR 0.58, 95%CI 0.45 – 0.74, p<0.001) ethnic groups had lower odds of reporting accessing Occupational Health services. There were no significant differences between White UK-born and UK-born ethnic minority groups. Sensitivity analyses excluding participants with long-term conditions produced similar findings (Supplementary Figure 2).

**Figure 1B.**
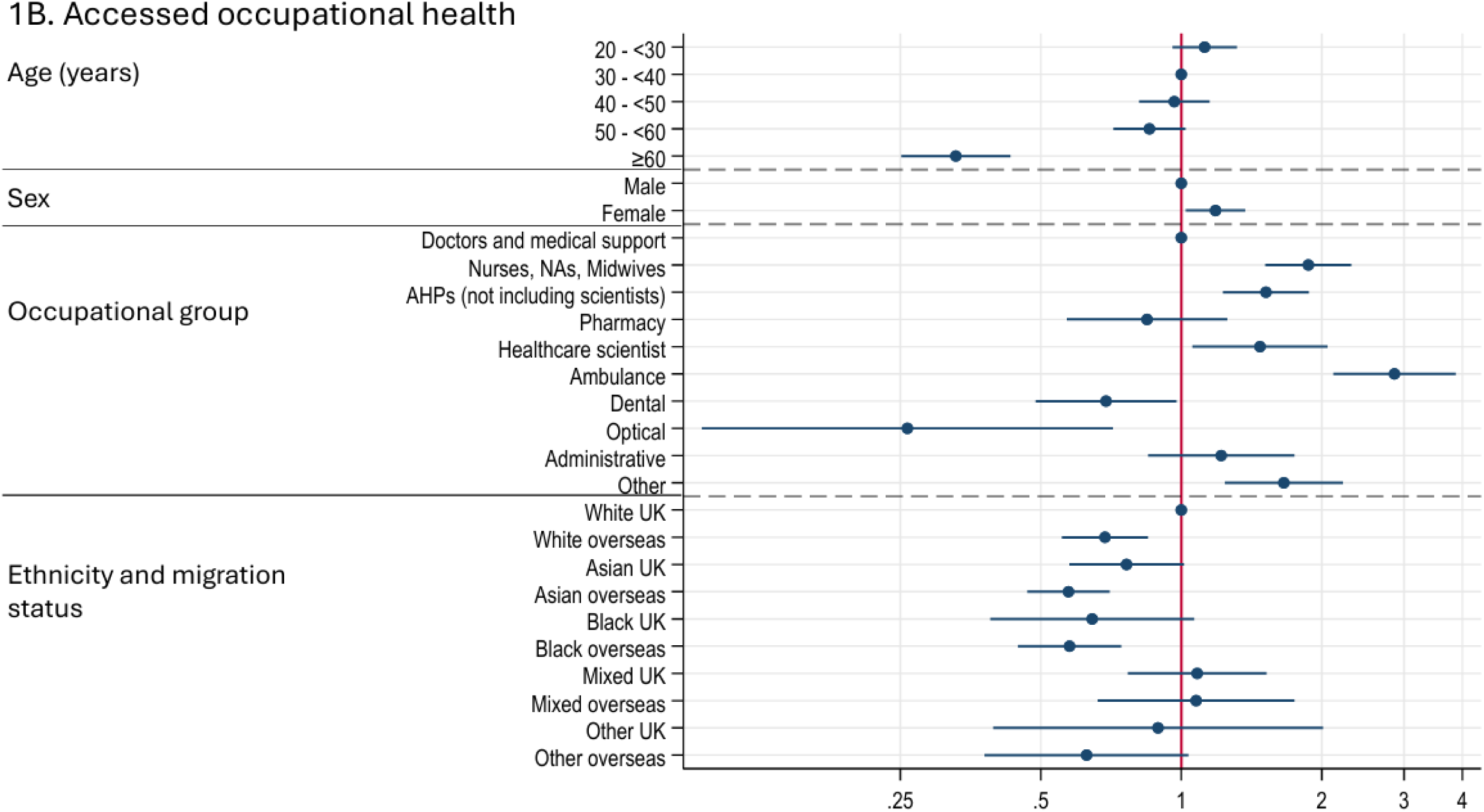
Forest Plots of adjusted Odds Ratios (aORs) and 95%CIs for access to Occupational Health. Models adjusted for age, sex, ethnicity, migration status, and occupation

Among eligible participants (staff aged 40 or above), 23.4% reported receiving an NHS Health Check in the previous 12 months. Excluding staff reporting a diagnosis of hypertension, 45.2% reported a blood pressure check. Excluding staff reporting a diagnosis of diabetes, 18.2% reported a blood glucose check. Although NHS health checks typically include blood pressure and blood glucose checks, approximately 45% of participants aged 40 or above reported having either blood pressure, blood glucose, or both checked, but not an NHS health check, indicating that these are overlapping but distinct measures of preventative health service usage.

Analyses of reporting having had an NHS health check, or a separate blood pressure or blood glucose check are presented in Figure 2. Female HCWs were less likely than male HCWs to report having an NHS health check in the past 12 months (aOR 0.65, 95%CI 0.55 – 0.77, p<0.001) but were more likely to report having blood pressure checked (aOR 1.30, 95%CI 1.17 – 1.44, p<0.001). Relative to Medical staff, Nurses had approximately one and a half times the odds of reporting having each of these health checks and ambulance workers had much higher odds of reporting having blood glucose (aOR 2.60, 95%CI 1.94 – 3.48, p<0.001) or blood pressure (aOR 1.70, 95%CI 1.32 – 2.19, p<0.001) checks. Black, Mixed and Other overseas-born staff had higher odds of reporting having an NHS health check, and almost every ethnic and migrant group had higher odds than White UK-born staff of reporting having had blood sugar checked. Asian and Other overseas-born groups however had lower odds of reporting having blood pressure checked. Whilst participants with diabetes or hypertension had already been excluded from the relevant analyses, results did not markedly change when those who reported any long-term conditions were also excluded (Supplementary Table 3).

**Figure 2.**
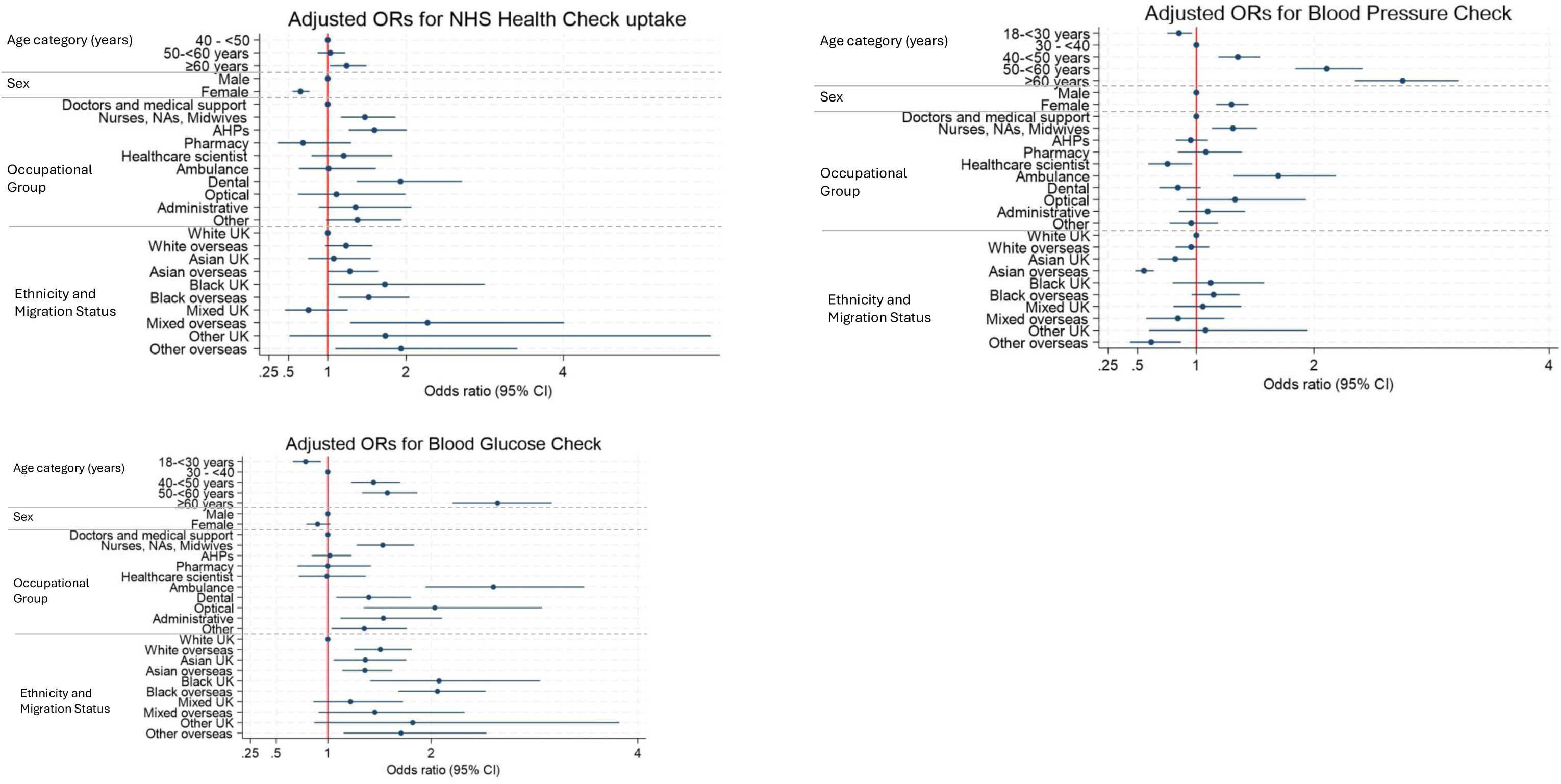
Panel Figure showing Forest Plots of adjusted Odds Ratios (aORs) and 95%CIs for uptake of NHS Check, Blood Pressure Check, and Blood Glucose Check. Models adjusted for age, sex, ethnicity, migration status, and occupation.

Analysis of cervical and bowel cancer screening are shown in Figure 3. As analysis of breast cancer screening in this occupational cohort restricted our sample significantly (as a screening offered only to females aged 50-71) we present findings with appropriately amended categories from this analysis in Supplementary Table 4. Odds for reporting having accessed cervical or bowel cancer screening were significantly lower in Asian overseas-born groups than White UK-born groups (Cervical: aOR 0.62, 95%CI 0.50 – 0.76; Bowel: aOR 0.68, 95%CI 0.48 - 0.95). There were no occupational differences in reporting accessing screening for either bowel or cervical cancer. As age increased, odds of reporting having had cervical cancer screening decreased, and the inverse relationship was observed for bowel cancer screening.

**Figure 3.**
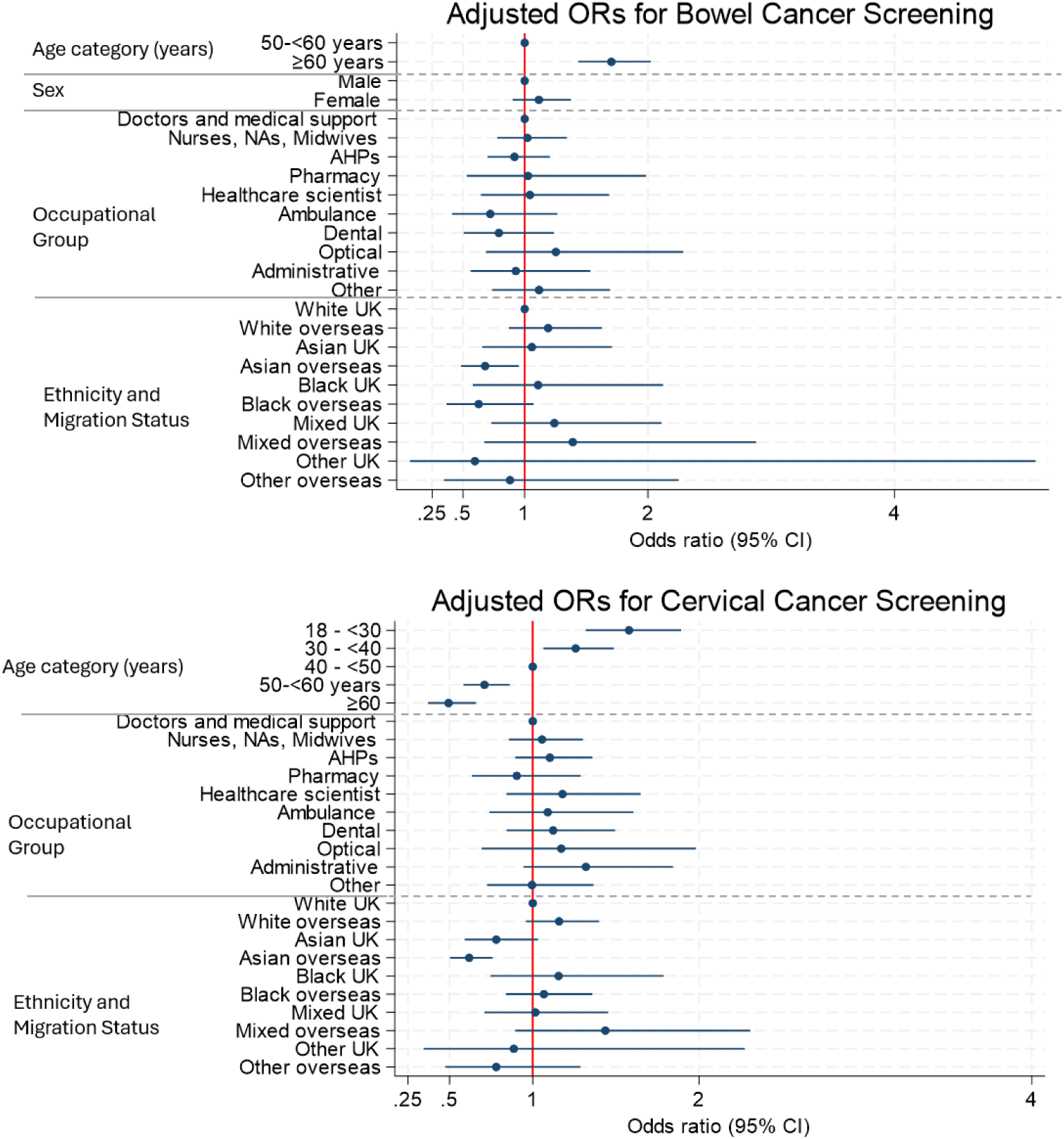
Panel Figure showing Forest Plots of adjusted Odds Ratios (aORs) and 95%CIs for uptake of Cervical and Bowel cancer screening. Models adjusted for age, sex, ethnicity, migration status, and occupation.

## Discussion

This large national study demonstrates substantial occupational, ethnic and migration-related inequalities in the use of preventative, screening and occupational health services among UK healthcare workers. We found that almost all ethnic-migratory groups tended towards higher odds of reporting having NHS Health Checks than White UK-born staff. Staff born overseas for all ethnic groups except the ‘Other’ group reported significantly lower odds of accessing Occupational Health services, and we also found significantly lower odds of reporting accessing bowel or cervical cancer screening in Asian staff born overseas. One of the most consistent findings across all our analyses was that doctors reported lower uptake of healthcare, preventative health and occupational health services than almost every other occupational group.

The limited nature of available data for making direct comparisons restricts the extent to which we can compare the findings identified here with wider population benchmarks. Strikingly however, in several regards our findings indicate that uptake of several healthcare services may be lower amongst HCWs than the general population. In a recent UK government report, 30% of staff with access to Occupational Health services at work reported having accessed them within the last 12 months [25]. This is a rate approximately double that reported in our HCW cohort (14.9%), though caution is required when making this comparison as it does not account for potential differences in underlying health. Our finding that approximately 23% of eligible HCWs reported having had an NHS Health Check in the last 12 months suggests that uptake may also be slightly lower here than that in the general population [26], though some caution is again required when making this comparison given variation in the time period considered for each group.

In other regards, patterns we identified aligned broadly with those reported in the general UK population, where access to many healthcare services appears to be socially and demographically patterned [27, 28]. Differences by gender (with women being more likely to access Occupational Health services and health services generally) were expected and mirror data in the general population [29]. However, the differences in uptake of an NHS health check by gender, with females being less likely to report access, were unexpected. Most studies conducted in the general population indicate that women are more likely to take up the NHS health check than men [30]. Further studies are required both to confirm this finding and to establish why the pattern may be different in a cohort of HCWs.

Our finding that doctors reported lower uptake of healthcare and occupational health services than almost every other occupational group may reflect cultural norms around self-care, time pressure, confidentiality concerns, or presenteeism within the medical profession [31, 32]. Given the potential relationship of appropriate healthcare service use and subsequent health, further research to expand this finding may now be required. Though the relatively small numbers accessing Occupational Health mean these findings should be interpreted cautiously, our finding that HCWs born overseas were consistently less likely to have accessed Occupational Health services than those born in the UK may be important. This finding may reflect variation in service availability, referral pathways, awareness of provision, and organisational policies across employers and healthcare settings. More concerningly, some migrant and ethnic minority staff may be reluctant to disclose health problems to an employer for fear of negative consequences, including potential impacts on career progression, perceptions of capability, stability of workplace roles, or workplace relationships [33, 34]. These concerns are understandable in the context of well-documented reports of ethnicity-based discrimination within the NHS [35] and have wide-reaching implications given the diversity of the NHS workforce. Further work is needed to clarify whether overall lower Occupational Health use reflects genuine lower need, structural barriers, or avoidance driven by concerns about stigma or discrimination. These findings could also be explained by the healthy migrant effect, however the differences persist when those diagnosed with long-term conditions are excluded from the analysis, making this a less likely explanation.

We have previously demonstrated the higher likelihood of reporting diabetes or hypertension in Asian and Black HCWs [20] which reflects broader patterns in the general population. Therefore, whilst it is reassuring that blood glucose checks are being reported more frequently in ethnic minority and migrant groups it is concerning that Asian HCWs born overseas are less likely to report having blood pressure checked in the past 12 months. We also identified the highly concerning finding that this same group are less likely to report engagement with the cervical and bowel cancer screening programmes, a finding which aligns with wider UK literature on this topic [36]. Together, these findings suggest that Asian Overseas-born HCWs may represent a priority group for proactive occupational health outreach, including tailored health promotion and facilitation of screening uptake.

Overall, our findings highlight opportunities to develop more integrated workplace health programmes. The NHS is uniquely positioned to deliver preventative health interventions through the workplace, given its size, infrastructure and established occupational health services. The marked differences in service use observed across occupational, ethnic and migration groups suggest that universal approaches alone may be insufficient. Co-designed workplace programmes that combine risk identification, targeted outreach, preventative screening, referral pathways and ongoing support may help address unmet health needs, reduce inequalities in service uptake, and subsequently improve workforce wellbeing, retention and patient care.

Our study has several strengths. The large and ethnically diverse sample, and the detailed ethnic and occupational data enable detailed comparisons across workforce groups with actionable implications for policy and employers. To the best of our knowledge, it is also the first exploration of this topic with a range of HCWs. Our study also has a number of limitations. As with any opt-in study, there is a risk of selection bias, and the use of self-report for screening outcomes means inaccuracies related to recall or social desirability bias are possible. Additionally, the small numbers of participants in some occupational and ethnic groups means caution is required when interpreting some of the findings. Finally, whilst our sensitivity analyses excluding participants with comorbidities partially mitigates the risk of differences in underlying health driving observed findings, it is possible that genuine health differences may explain some of the variation. Notably, this concern is somewhat less relevant for the screening outcomes, which are offered primarily on the basis of factors such as age and sex. Further research designed to account for this more stringently is now required in order to build on the potentially important signals identified here.

In conclusion, healthcare service and screening utilisation vary substantially across occupational, ethnic and migration groups within the UK healthcare workforce, revealing important gaps in preventative care. Several patterns in our findings mirror those identified in general population data, though we also found evidence that cautiously suggests engagement with some services (e.g. NHS Health Check, Occupational Health) may be lower in the HCW population. These data should be used in concert with data on the prevalence and patterns of long-term conditions and sickness absence in HCWs to develop proactive, equity-focused models that identify and engage groups at greatest risk of unmet preventative health needs. Such interventions could improve engagement with preventative health services among healthcare worker groups currently underserved by existing approaches, improving workforce wellbeing, supporting retention and ultimately benefiting patient care.

## Data Availability

The data dictionary for UK-REACH is available at: https://uk-reach.org/data-dictionary/. The data used for this study are available from the corresponding author upon reasonable request.

## Contributors

MP conceived the overarching UK-REACH study from which this data was drawn. MP, KW, and CAM conceived the present analysis. CAM and JO drafted the manuscript and conducted the analyses. MP, CAM, and JO assessed and verified the data. All other authors contributed to refining the manuscript. All authors were permitted full access to the study data, approved the final submission, and accepted responsibility for the decision to submit for publication.

## Acknowledgements

This study was supported by the National Institute for Health and Care Research (NIHR) Leicester BRC. The views expressed are those of the author(s) and not necessarily those of the NIHR or the Department of Health and Social Care. KK is supported by the National Institute for Health Research (NIHR) Applied Research Collaboration East Midlands (ARC EM) (NIHR209631), NIHR Global Research Centre for Multiple Long Term Conditions (NIHR203257), NIHR Cross NIHR Collaboration for Multiple Long Term Conditions (NIHR207000), NIHR Leicester Biomedical Research Centre (BRC) NIHR203327) and the British Heart Foundation (BHF) Centre of Excellence (RE/24/130031).

